# POP-SCOPE: a Bayesian Evidence Synthesis Toward Patient-Level Decision Support for Pelvic Organ Prolapse Surgery

**DOI:** 10.64898/2026.12.01.26369277

**Authors:** Sara Hussein Aly, Matteo Martina, Stefano Pautasso, Matteo Mancarella, Annamaria Ferrero, Lorenzo Novara, Luca Giuseppe Sgró

## Abstract

Clinical outcomes after pelvic organ prolapse (POP) surgery are reported across different procedures, populations, endpoints, and follow-up periods, complicating the translation of published evidence into patient-oriented risk information. We developed POP-SCOPE (Pelvic Organ Prolapse: Bayesian Synthesis of Clinical Outcomes and Procedure Evidence) as a proof-of-concept linking evidence synthesis to an interactive research calculator, available at https://mattmartunito.github.io/POP-SCOPE/. From a selected, non-systematic collection of 28 publications and 58 treatment groups, we derived source-specific Bayesian risk estimates for 16 randomized trial arms and reconstructed seven longitudinal trajectories through 60 months from repeated aggregate observations. The models reproduced source-reported trends with satisfactory computational diagnostics and generally stable results in sensitivity analyses. Five-year clinical-composite failure estimates ranged from 34.8% to 69.5% across different source groups. The calculator presents these estimates and their uncertainty alongside exploratory scenarios obtained through published prognostic associations. We examined its applicability using a 12-month benchmark from Hwang et al. (2024) randomized trial and a secondary analysis of 77 patients undergoing modified McCall culdoplasty reported by Mancarella et al. (2022). In Hwang, agreement with the SUPeR VH+ULS estimate depended on missing-outcome assumptions, and profile adjustment did not improve numerical agreement. In Mancarella, observed anterior recurrence and SUPeR clinical-composite failure partially agreed, but represented different outcomes, precluding direct calibration assessment. POP-SCOPE makes source-defined, time-specific surgical risks and uncertainty accessible for discussing published outcomes and provides a foundation for future multicenter patient-level calibration and independent validation.

## Introduction

Pelvic organ prolapse (POP) is a common pelvic floor disorder whose prevalence increases with age, making it an important concern in women’s health during midlife and beyond [1, 2]. Its clinical impact extends beyond vaginal bulging to urinary, bowel, and sexual symptoms, potentially affecting daily activities, physical well-being, and quality of life [3]. For women considering surgical treatment, the durability of anatomical and symptomatic improvement is particularly relevant, as outcomes may evolve over several years. Surgical outcomes are measured in multiple ways, including anatomical descent on Pelvic Organ Prolapse Quantification (POP-Q) examination, bothersome bulge symptoms, retreatment, repeat surgery, and composite endpoints. Although related, these measures are not interchangeable. In the OPTIMAL trial, for example, estimated cumulative composite failure increased over five years even as prolapse symptoms remained improved relative to baseline [4]. Anatomical and patient-reported outcomes therefore capture different dimensions of surgical benefit.

Randomized trials provide direct comparisons between selected procedures, but coverage across operations remains uneven. OPTIMAL, SAVE-U, SUPeR, SAM, LAVA, and SALTO-2 compared ULS with SSLF; native-tissue SSH with VH+ULS; graft-augmented SSH with VH+ULS; modified Manchester repair with SSH; laparoscopic sacrohysteropexy with SSH; and laparoscopic sacrocolpopexy with vaginal sacrospinous fixation, respectively [4–9]. Other publications focus on vaginal ULS and high ULS; SSLF; native-tissue or graft-augmented SSH; McCall culdoplasty; modified Manchester repair; abdominal or laparoscopic sacrohysteropexy; open, laparoscopic, robotic, or route-mixed sacrocolpopexy; lateral suspension, including Dubuisson and vNOTES approaches; and vaginal mesh procedures [10–29]. Some reports varied suture material or combined apical and compartment repairs. Populations, endpoints, and follow-up also differed.

Clinical guidance and evidence syntheses place these findings in a broader context that includes patient characteristics, safety, and clinical judgment [30–32]. Nguyen et al.’s 2026 systematic review and network meta-analysis included 58 randomized trials, 6,846 participants, and 24 apical procedures [33]. At 1–3 years, its network estimates associated vaginal, abdominal, and laparoscopic mesh repairs with lower anatomical recurrence than vaginal native-tissue repair (relative risks, 0.59–0.66). Indirect network comparisons did not identify significant differences in continuous POP-Q measurements; that network also showed significant global inconsistency for this outcome (Q = 21.57, df = 3, p < 0.0001). These results illustrate that conclusions depend on the outcome and synthesis method, but do not provide a common absolute-risk trajectory for every source-defined operation or a decision support system (DSS).

Patient-level decision support requires a baseline estimate for a defined procedure and outcome, prognostic information measured in the intended population, and evaluation against observed outcomes. Most published reports provide aggregate counts or risks rather than patient characteristics and outcomes, so their joint distributions cannot be recovered. Applying published associations to a study-level risk can illustrate a possible profile shift, but it does not create a calibrated individual probability [34, 35]. Sharing well-documented, de-identified data and analysis code, subject to appropriate privacy and governance safeguards, would facilitate independent reanalysis and the development and calibration of patient-level models, consistent with FAIR data stewardship principles and clinical-trial data-sharing recommendations [36, 37].

To address this gap, we developed POP-SCOPE (Pelvic Organ Prolapse: Bayesian Synthesis of Clinical Outcomes and Procedure Evidence) as a proof of concept for translating heterogeneous clinical evidence into an interactive, evidence-based research calculator (available at https://mattmartunito.github.io/POP-SCOPE/), with the longer-term goal of supporting individualized decision-making in pelvic organ prolapse surgery. We first established a source-specific Bayesian framework to estimate absolute surgical outcome risks and reconstruct longitudinal trajectories while preserving differences in procedures, study populations, outcome definitions, and follow-up. Our central objective was to demonstrate how these estimates could be integrated into a calculator that presents literature-derived risks, their uncertainty, and exploratory patient-profile scenarios based on published prognostic associations. To further investigate the applicability and limitations of this approach, we performed two complementary analyses: a 12-month benchmark using the vaginal hysterectomy with uterosacral ligament suspension arm of the Hwang et al. (2024) [18] randomized trial, and an exploratory comparison with anterior recurrence outcomes from 77 patients undergoing modified McCall culdoplasty reported by Mancarella et al. (2022) [38]. Together, these analyses explored how outcome definitions, missing-data assumptions, and patient characteristics influence the interpretation of literature-derived estimates and helped identify the requirements for future patient-level validation.

## Methods

### Evidence identification and extraction

We assembled a selected, non-systematic collection of clinical studies of surgery for pelvic organ prolapse. Evidence was identified through PubMed/MEDLINE and Scopus searches, supplementary Google Scholar searches, and reference lists of relevant trials, reviews, and clinical guidance. The search was updated through October 2026. Publications were eligible for the catalogue when they reported clinical outcomes after an identifiable operation or operative bundle for POP. Eligible designs included randomized trials, linked follow-up reports, secondary analyses, and observational clinical studies. Outcomes of interest included anatomical recurrence or support, surgical success or failure, symptoms, retreatment or repeat surgery, quality of life, and functional outcomes. Reviews, guidelines, and consensus statements were used for context but were not counted as clinical publications; external prognostic-association sources were recorded separately. The catalogue was not intended as an exhaustive systematic review, and no formal screening flow or risk-of-bias assessment was used. One reviewer abstracted the study and outcome information, and a second researcher checked the extracted items against the source publications. Multiple publications describing the same trial or patient cohort were linked to that source rather than treated as independent patient populations.

### Design and evidence scope

The evidence catalogue comprised 28 clinical publications and 58 study-treatment groups (individual randomized arms or procedure groups). These are catalogue counts, not numbers of patients or independent model observations. A source-level entry represents one reported outcome for a group at a specified follow-up time, with the numerical result and uncertainty when available. Only entries with compatible quantitative data contributed to the corresponding analysis. The catalogue covered vaginal native-tissue apical suspensions (ULS, SSLF, and SSH), vaginal hysterectomy with apical suspension, modified Manchester repair, abdominal and laparoscopic sacrohysteropexy, open, laparoscopic, and robotic sacrocolpopexy, laparoscopic lateral suspension, transvaginal mesh and graft-augmented procedures, and vNOTES approaches. The framework did not pool across techniques or combine anatomical recurrence, clinical composites, surgical failure, symptoms, or reoperation into a common endpoint. Groups with interpretable event counts at a defined time contributed to fixed-horizon estimates; groups with repeated cumulative estimates and uncertainty contributed to longitudinal reconstructions. Other reports remained in the evidence map. Linked publications from the same randomized cohort were treated as reports from one study population, not as independent samples; 10-year SAVE-U and SUPeR extensions [39, 40] were mapped but not used to extend the primary 60-month trajectories because follow-up participation and reporting differed. Supplementary Table S1 lists all 58 groups and their quantitative disposition; Supplementary Table S2 summarizes source characteristics and analytical roles. Surgical abbreviations are ULS, uterosacral ligament suspension; SSLF, sacrospinous ligament fixation; SSH, sacrospinous hysteropexy; SCP, sacrocolpopexy; LSH, laparoscopic sacrohysteropexy; ASH, abdominal sacrohysteropexy; LLS, laparoscopic lateral suspension; VH, vaginal hysterectomy; TVM, transvaginal mesh; and vNOTES, vaginal natural orifice transluminal endoscopic surgery.

### Outcome definitions and analysis populations

Outcomes were analyzed as defined by each source. Anatomical recurrence refers to a specified POP-Q finding. Apical surgical failure may also include bothersome bulge symptoms or retreatment, according to the study definition. Clinical composite failure combines the components specified by the source and is not interchangeable with anatomical recurrence or repeat surgery alone. The fixed-horizon analysis included eight randomized comparisons with event counts for 16 treatment arms. When a source reported success, we calculated failures as the complement of success for SAVE-U [5], SAM [7], SALTO-2 [9], and Veisi et al. [11], retaining the original endpoint definition. LAVA [8] contributed 12-month apical surgical-failure counts in the intention-to-treat population with last-observation-carried-forward, replacing a missing value with the most recent observed value for that subject or series (LOCF); Gomaa et al. [28] contributed apical anatomical-recurrence counts. Khin et al. [10] contributed the available-case 12-month secondary composite in a randomized comparison of absorbable and permanent SSLF sutures. Siddighi and Hardesty [12] contributed complete-case primary-composite counts (7/47 and 9/50), not the full randomized denominators. The Hwang et al. trial [18] was not used in fitting; its published VH+USLS arm outcomes were reserved for a separate 12-month aggregate benchmark using both the LOCF and conservative-imputation analyses, replacing missing outcomes with the worst possible scenario (recurrence). Karadağ et al. [29] reported recurrence in 3/33 and 12/35 participants after variable follow-up (mean approximately 25.5 months) without a common assessment time or operational recurrence definition. These proportions were retained separately and were not treated as cumulative risk at 25.5 months.

### Fixed-horizon Bayesian estimates

For each eligible arm-level count of *x* events among *n* participants, we used a binomial likelihood and a Jeffreys prior, Beta(0.5, 0.5) [41]. The resulting Bayesian distribution was Beta(*x* + 0.5, *n* − *x* + 0.5). We report its median and equal-tailed 95% credible interval (CrI), bounded by the 2.5th and 97.5th percentiles. Each arm was estimated independently, without pooling across studies, procedures, endpoints, populations, or follow-up times. Within-trial risk differences (arm 1 minus arm 2, in percentage points) were calculated from 200,000 independent draws from the matched arm distributions. Contrasts were calculated only when trial, endpoint, analysis population, and follow-up matched.

### Longitudinal reconstruction

Seven source-specific longitudinal trajectories were reconstructed from 37 repeated aggregate estimates: two OPTIMAL arms (ULS and SSLF), two SUPeR arms (graft-augmented SSH and VH+ULS), and the three modified intention-to-treat (MITT) groups reported by Menefee et al. [27]. OPTIMAL supplied six follow-up assessment time points per arm from 6 to 60 months; SUPeR and Menefee supplied five per group from 12 to 60 months. A reported assessment time point is called a follow-up visit in Supplementary Table S3; the 37 entries are arm- or group-specific estimates, not 37 independent patient samples. OPTIMAL reported adjusted Kaplan–Meier cumulative risks and confidence intervals. For SUPeR, cumulative classified failures and denominators were used to calculate proportions and Wilson intervals. Menefee et al. reported adjusted cumulative risks and intervals from a published piecewise-exponential model. A separate Bayesian piecewise-exponential model was fitted to each arm or group, assuming a constant hazard within each interval. The first-interval log hazard had a Normal(log(0.005), 1.5) prior; subsequent log hazards followed a first-order normal random walk with a half-normal prior (scale, 0.70) on the standard deviation of changes. Published logit risks were represented by multivariate normal observations centered on model-implied logit risks, using uncertainty reconstructed from source intervals. Because the sources did not report the joint sampling covariance across repeated follow-up estimates, the primary model assumed a common within-arm correlation of 0.50. Alternative correlations were examined in sensitivity analyses. Monthly cumulative risks were derived through 60 months; values between reported assessment times are model-reconstructed, and no values were extrapolated beyond 60 months. Menefee’s native-tissue group combined ULS and SSLF; its sacrocolpopexy group combined open, laparoscopic, and robotic routes; and its third group received transvaginal mesh (Uphold LITE). These pooled groups do not provide separate estimates for their component procedures. Risk differences were calculated at shared assessment times within OPTIMAL, SUPeR, and the three Menefee groups. The arms were fitted independently, so model-derived contrasts used independent draws and assumed zero between-arm covariance; they do not replace the trials’ adjusted treatment-effect analyses.

### Calculator development and patient-profile scenarios

The calculator uses four fixed-horizon clinical-composite estimates (the two SAVE-U arms at 60 months and the two SAM arms at 24 months) and the seven longitudinal trajectories described above. Four prognostic associations from the secondary SAVE-U analysis by Schulten et al. [34], which used repeated-measures generalized linear mixed modelling over five years, contribute to the profile shift: BMI per kg/m², POP-Q Ba per cm, age 60 years or older, and current smoking. The published overall-stage coefficient (OR, 0.52; 95% CI, 0.22–1.23) is not applied because it was imprecise and inverse. The same analysis reported coefficients for POP-Q Bp (OR, 1.18; 95% CI, 0.91–1.51), point C (OR, 1.04; 95% CI, 0.88–1.23), and genital hiatus (OR, 0.88; 95% CI, 0.61–1.29); these imprecise associations are not used in the calculator. Points Aa and Ap were not included in that composite-outcome predictor model. A separate association for complete levator ani avulsion comes from an anatomical-recurrence meta-analysis [35] and is available only as an optional exploratory extrapolation to clinical-composite risk.

For each draw of a source-derived risk and each entered profile, the calculator applies the following log-odds shift:

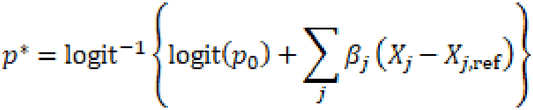

Here, *p0* is a draw from the source-specific risk distribution at the selected follow-up time and *p\** is the profile-scenario value. *Xj* is the patient’s value for predictor *j*, X*_j,ref_* is its reference value, and β*_j_* = ln(OR*_j_*), where ORj is the published odds ratio. BMI and Ba enter as continuous differences from the reference values; age 60 years or older and current smoking enter as binary indicators. The inverse-logit transformation returns the shifted value to the probability scale. The reference profile is BMI 26 kg/m², Ba 0 cm, age under 60 years, and no current smoking; absence of complete levator avulsion is the reference for the optional levator scenario. No stage value is included in this profile calculation.

Odds-ratio coefficients were sampled independently from normal distributions centered on the logarithm of the published odds ratio. Their standard errors were reconstructed from the reported 95% confidence limits on the log scale as [ln(upper limit) − ln(lower limit)]/(2 × 1.96). The joint covariance matrix of the published prognostic coefficients was unavailable; coefficient draws were therefore treated as independent, despite the predictors having been assessed within the same clinical study. For the public calculator, fixed-horizon scenarios use 8,000 draws and each trajectory scenario uses the 2,000 stored trajectory draws. Within a trajectory, a sampled coefficient shift is held constant across follow-up times. The baseline risk and prognostic coefficients are treated as independent. The source risk is not estimated conditional on the reference profile, and the published associations are transported across procedures, populations, and horizons. The calculator therefore displays an exploratory scenario beside the source estimate; it does not provide a calibrated patient-specific prediction or a treatment-effect estimate conditional on patient characteristics.

### Hwang trial aggregate benchmark

A 12-month simulation was derived from the participant-level supplementary spreadsheet accompanying the Hwang randomized trial [18]. The trial compared minimally invasive sacrohysteropexy with vaginal hysterectomy plus uterosacral ligament suspension (VH+USLS) in women aged 55 years or older with symptomatic uterovaginal prolapse. The spreadsheet contained 121 records with an assigned treatment group: 60 sacrohysteropexy and 61 VH+USLS. The analysis was restricted to the 61 VH+USLS records, whose 12-month primary-composite outcome was coded under both last observation carried forward (LOCF) and conservative-imputation rules. The trial-defined composite comprised POP-Q stage II or higher, bothersome vaginal bulge symptoms, or retreatment for prolapse. Both binary outcome fields were populated for all 61 records; 9 records were coded as failures under LOCF and 20 under conservative imputation. These counts describe two missing-outcome codings of the same spreadsheet records, not separate cohorts or the complete randomized intention-to-treat population. Observed proportions were calculated and exact 95% binomial confidence intervals from the 61-record dataset for each coding. For the aggregate benchmark, independent draws from the corresponding Jeffreys Beta distribution and the previously fitted 12-month SUPeR VH+ULS trajectory were compared; differences were defined as SUPER minus Hwang. Hwang data did not contribute to fitting the SUPER trajectory.

### Mauriziano Hospital cohort exploratory comparison

A secondary analysis of the 77 participants in the modified McCall culdoplasty-alone group reported by Mancarella et al. [38] at Umberto I Mauriziano Hospital, Turin, Italy was performed. Participants had anterior and central POP and underwent vaginal hysterectomy with anterior colporrhaphy and modified McCall culdoplasty; a minimum 12-month follow-up was required. The source study excluded graft use, concurrent surgery for stress urinary incontinence, and reoperation for POP recurrence within 12 months. Operative dates in the analyzed group ranged from 10 May 2004 to 23 August 2019. Eligibility for this secondary analysis required age, BMI, preoperative POP-Q Ba, anterior-recurrence status, and follow-up time; all 77 records in the selected source group had these fields. The endpoint was anterior recurrence, interpreted as POP-Q stage II or higher according to the coding convention confirmed by the clinical data owner; the original individual examination records were not independently re-adjudicated for this secondary analysis. Recurrence was treated as an event at its recorded month; participants without a coded recurrence were considered recurrence-free through their last recorded assessment and right-censored at that month. Follow-up was recorded in months. At tied months, events were processed before censorings. Cumulative recurrence was estimated using the Kaplan–Meier method with 95% confidence intervals and median follow-up using the reverse Kaplan–Meier method. Kaplan–Meier estimation assumes non-informative censoring; reasons for follow-up ending were unavailable, so this assumption could not be assessed. Anterior endpoint was selected because it was recorded consistently in the modified McCall-alone group; it does not measure isolated apical support failure. For context, the 18-month estimate was extracted from the SUPeR VH+ULS trajectory previously fitted using the published trial data alone [4]. ULS was selected because both operations provide vaginal apical support involving the uterosacral ligament complex. The retrospective comparison of modified McCall and Shull suspension by Spelzini et al. [42] provides related anatomical context but does not establish procedural or risk equivalence. The SUPeR 18-month value was reconstructed between its reported 12- and 24-month assessments. This comparison was descriptive and was not used to fit the model or assess predictive calibration. In a separate exploratory calculation, we entered the age, BMI, and POP-Q Ba values from these 77 records into the profile calculator. For each stored draw of the 18-month SUPeR VH+ULS source estimate and independently sampled coefficients for age, BMI, and Ba, we applied the log-odds shift to each profile and calculated the mean shifted probability across the 77 profiles. The median and equal-tailed 95% CrI of these draw-wise means are reported. Smoking was unavailable and was not assigned; the overall-stage coefficient was not used under the calculator specification. This cohort-level scenario summarizes transported source estimates and is not an estimate of observed local recurrence or a calibration assessment.

### Sensitivity analyses and computation

For the longitudinal models, four sensitivity specifications changed either the assumed within-arm visit correlation (0.50 in the primary model versus 0.00 or 0.90) or the random-walk prior scale (0.70 versus 0.40 or 1.00). Primary fits used four chains of 4,000 iterations each, including 2,000 warm-up iterations; sensitivity fits used four chains of 2,000 iterations, including 1,000 warm-up iterations. Sampling used Stan’s No-U-Turn Sampler (adapt_delta = 0.999; maximum tree depth = 14), with reproducible seeds for each arm and specification. We assessed convergence using R-hat, effective sample size, divergent transitions, and maximum tree-depth hits. As an in-sample predictive check, we compared each of the 37 reported visit estimates with the fitted model’s corresponding 95% predictive interval. This assesses compatibility with the aggregate observations used to construct the trajectories, not external predictive validity. Models were fitted in R 4.3.1 using rstan 2.32.7 and Stan [43–45]. Fixed-horizon estimates came from the corresponding Beta posteriors; matched-arm risk differences were based on independent posterior draws. The literature models used published aggregate data only.

## Results

### Evidence coverage and quantitative eligibility

The literature collection comprised 28 clinical publications and 58 study-treatment groups. A group is one treatment arm or procedure group within a study. Eight randomized comparisons contributed 16 arm-level event counts to the fixed-horizon analyses. Three sources (OPTIMAL, SUPeR, and Menefee et al. [27]) contributed 37 repeated aggregate estimates used to reconstruct seven source-specific trajectories through 60 months (Figure 1). Hwang et al. [18] was retained for a separate aggregate benchmark and was not used to fit the model. Supplementary Table S1 lists the disposition of all groups, Supplementary Table S2 summarizes study characteristics and analytical roles, and Supplementary Table S3 presents the 37 source-reported assessment-time inputs with their reconstructed estimates.

**Figure 1.**
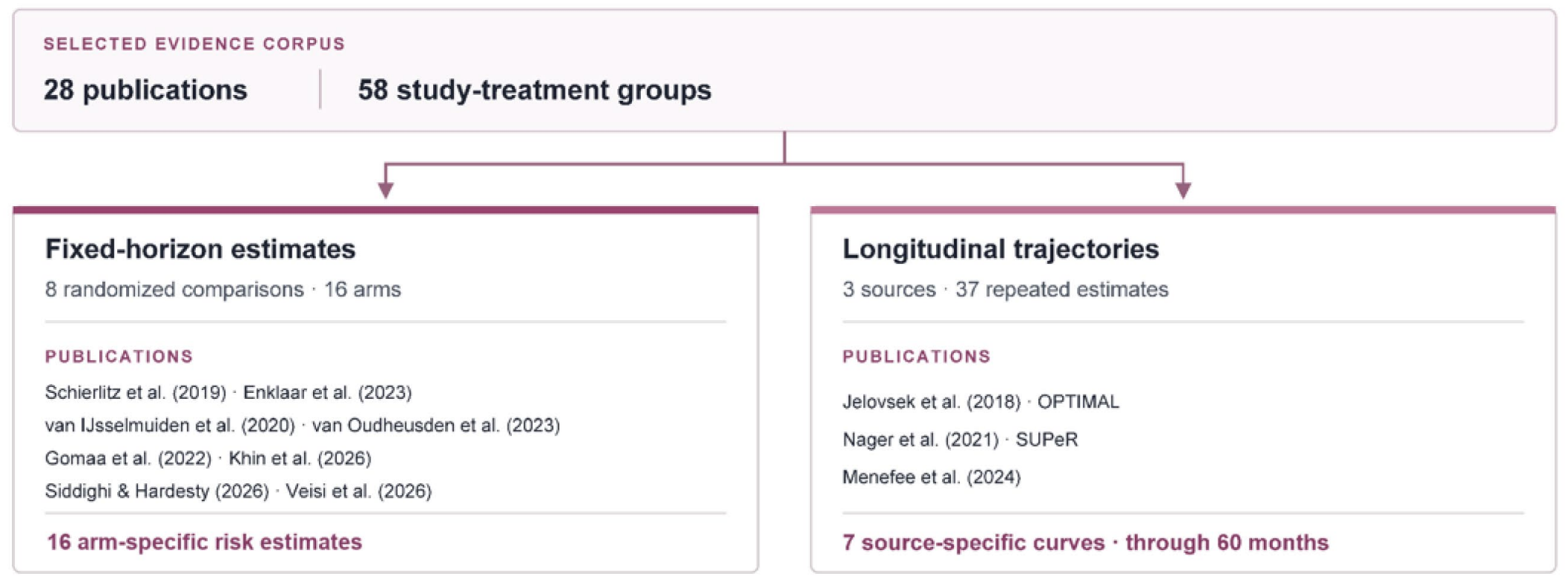
Evidence corpus and quantitative analyses. The catalogue included 28 publications and 58 study-treatment groups. Eight randomized comparisons supported 16 fixed-horizon arm estimates; 37 repeated aggregate estimates from OPTIMAL, SUPeR, and Menefee et al. supported seven source-specific trajectories through 60 months.

### Fixed-horizon estimates

Table 1 presents the 16 arm-level model-estimated risks at the source-reported follow-up for anatomical recurrence, apical surgical failure, or clinical-composite failure. Each estimate retains the source’s endpoint and analysis population; the percentages do not form a common recurrence scale. Supplementary Table S2 gives the corresponding outcome definitions and analysis sets.

**Table 1.** Fixed-horizon model-estimated risks.

| **Study** | **Procedure as analysed** | **Outcome** | **Months** | **Events/N** | **Risk, % (95% CrI)** |
|---|---|---|---|---|---|
| **Gomaa et al.** [28] | Abdominal sacrohysteropexy | Anatomical recurrence | 12 | 2/37 | 5.8 (1.1-16.2) |
| **Gomaa et al.** [28] | Native-tissue SSH | Anatomical recurrence | 12 | 7/35 | 20.3 (9.4-35.3) |
| **Khin et al.** [10] | SSLF, absorbable suture | Composite failure | 12 | 10/23 | 43.6 (25.0-63.5) |
| **Khin et al.** [10] | SSLF, permanent suture | Composite failure | 12 | 9/18 | 50.0 (28.4-71.6) |
| **LAVA** [8] | Laparoscopic sacrohysteropexy | Surgical failure | 12 | 1/64 | 1.8 (0.2-7.1) |
| **LAVA** [8] | Native-tissue SSH | Surgical failure | 12 | 2/61 | 3.5 (0.7-10.1) |
| **Siddighi et al.** [12] | Robotic sacrocolpopexy | Composite failure | 12 | 7/47 | 15.1 (6.9-27.0) |
| **Siddighi et al.** [12] | Transvaginal ULS | Composite failure | 12 | 9/50 | 18.2 (9.3-30.3) |
| **SALTO-2** [9] | Laparoscopic SCP | Composite failure | 12 | 3/28 | 11.2 (3.1-25.9) |
| **SALTO-2** [9] | Native-tissue SSLF | Composite failure | 12 | 4/29 | 14.2 (4.8-29.5) |
| **SAM** [7] | Native-tissue SSH | Composite failure | 24 | 45/196 | 23.0 (17.5-29.2) |
| **SAM** [7] | Modified Manchester repair | Composite failure | 24 | 25/197 | 12.8 (8.6-17.9) |
| **SAVE-U** [5] | Vaginal hysterectomy + ULS | Composite failure | 60 | 25/102 | 24.6 (17.0-33.5) |
| **SAVE-U** [5] | Native-tissue SSH | Composite failure | 60 | 13/102 | 12.9 (7.3-20.2) |
| **Veisi et al.** [11] | Abdominal sacrohysteropexy | Surgical failure | 12 | 5/30 | 17.0 (6.7-32.7) |
| **Veisi et al.** [11] | Open abdominal high ULS | Surgical failure | 12 | 3/30 | 10.5 (2.9-24.3) |

These estimates describe absolute risk within each study arm, not comparative treatment effects. Contrasts were calculated only within trials with matched endpoints, populations, and follow-up.

The 95% CrIs for fixed-horizon risk differences excluded zero in two of eight comparisons (Table 2). In SAM, composite failure at 24 months was 10.2 percentage points higher after native-tissue SSH than after modified Manchester repair (95% CrI, 2.8–17.7). In SAVE-U, the 60-month difference was 11.6 points higher after VH+ULS than after native-tissue SSH (95% CrI, 1.1–22.2); the remaining six intervals included zero. Karadağ et al. [29] reported recurrence in 3/33 patients after vaginally assisted laparoscopic sacrocolpopexy with hysterectomy and 12/35 after hysterectomy with McCall culdoplasty. The descriptive Bayesian contrast was −24.4 percentage points (95% CrI, −42.8 to −5.9; Supplementary Table S4). Because follow-up was variable and no common assessment time was provided, this is not a fixed-horizon risk difference.

**Table 2.** Within-trial risk differences at fixed follow-up.

| **Study** | **Procedure comparison (arm 1 vs arm 2)** | **Outcome** | **Follow-up** | **Risk difference, pp (95% CrI)** |
|---|---|---|---|---|
| **Gomaa et al.** [28] | Abdominal sacrohysteropexy vs Native-tissue SSH | Anatomical recurrence | 12 months | -14.0 (-30.2 to +0.4) |
| **Khin et al.** [10] | SSLF, absorbable suture vs SSLF, permanent suture | Composite failure | 12 months | -6.3 (-35.1 to +23.0) |
| **LAVA** [8] | Laparoscopic sacrohysteropexy vs Native-tissue SSH | Surgical failure | 12 months | -1.5 (-8.3 to +4.3) |
| **Siddighi et al.** [12] | Robotic sacrocolpopexy vs Transvaginal ULS | Composite failure | 12 months | -3.1 (-17.7 to +11.8) |
| **SALTO-2** [9] | Laparoscopic SCP vs Native-tissue SSLF | Composite failure | 12 months | -2.9 (-20.5 to +14.3) |
| **SAM** [7] | Native-tissue SSH vs Modified Manchester repair | Composite failure | 24 months | +10.2 (2.8 to 17.7) |
| **SAVE-U** [5] | Vaginal hysterectomy + ULS vs Native-tissue SSH | Composite failure | 60 months | +11.6 (1.1 to 22.2) |
| **Veisi et al.** [11] | Abdominal sacrohysteropexy vs Open abdominal high ULS | Surgical failure | 12 months | +6.3 (-10.7 to +24.0) |

### Longitudinal trajectories

Seven source-specific trajectories were reconstructed through 60 months: ULS and SSLF in OPTIMAL; graft-augmented SSH and vaginal hysterectomy plus ULS in SUPeR; and three pooled groups in Menefee et al. Table 3 reports the 60-month median risks and 95% credible intervals. Median cumulative failure risk increased over follow-up in all seven trajectories.

**Table 3.** Cumulative risks at 60 months.

| **Trial** | **Procedure or group as reported** | **Median risk, %** | **95% CrI** |
|---|---|---|---|
| OPTIMAL [4] | Uterosacral ligament suspension | 60.7 | 50.7-70.0 |
| OPTIMAL [4] | Native-tissue SSLF | 69.5 | 58.6-79.0 |
| SUPeR [6] | Graft-augmented sacrospinous hysteropexy | 37.3 | 28.2-47.1 |
| SUPeR [6] | Vaginal hysterectomy + ULS | 53.2 | 43.2-62.7 |
| Menefee et al. [27] | Native-tissue repair group; ULS or SSLF pooled as reported | 53.6 | 43.9-62.8 |
| Menefee et al. [27] | Sacrocolpopexy; open, laparoscopic, or robotic route pooled as reported | 34.8 | 26.7-44.0 |
| Menefee et al. [27] | Transvaginal mesh (Uphold LITE) | 36.6 | 28.4-45.4 |

Supplementary Table S3 places each of the 37 source-reported cumulative estimates beside the model-reconstructed estimate at the same assessment time. Based on displayed rounded values, absolute differences ranged from 0.1 to 3.1 percentage points and from 0.2 to 0.8 points at 60 months. This agreement is expected because the source estimates were model inputs. The reconstruction supplies a monthly trajectory and a reusable representation of uncertainty; it is not an independent test of the source estimates.

At 60 months, OPTIMAL yielded reconstructed risks of 60.7% after ULS and 69.5% after SSLF, a model-derived difference of −8.8 percentage points (95% CrI, −22.6 to +5.4). The corresponding SUPeR estimates were 37.3% after graft-augmented SSH and 53.2% after vaginal hysterectomy plus ULS, a difference of −15.7 percentage points (95% CrI, −29.1 to −1.9). In Menefee et al. [27], risks were 53.6% for the pooled native-tissue group, 34.8% for sacrocolpopexy, and 36.6% for transvaginal mesh. Table 4 summarizes the 60-month contrasts; Supplementary Table S6 reports differences at all 26 common visits.

**Table 4.** Model-derived risk differences at 60 months.

| **Trial** | **Arm 1** | **Arm 2** | **Risk difference, pp (95% CrI)** |
|---|---|---|---|
| OPTIMAL [4] | Uterosacral ligament suspension | Sacrospinous ligament fixation | -8.8 (-22.6 to +5.4) |
| SUPeR [6] | Graft-augmented sacrospinous hysteropexy | Vaginal hysterectomy plus ULS | -15.7 (-29.1 to -1.9) |
| Menefee et al. [27] | Native-tissue repair group; ULS or SSLF | Sacrocolpopexy; open, laparoscopic, or robotic route pooled as reported | +18.6 (+5.4 to +31.1) |
| Menefee et al. [27] | Native-tissue repair group; ULS or SSLF | Transvaginal mesh (Uphold LITE) | +16.8 (+3.8 to +29.4) |
| Menefee et al. [27] | Sacrocolpopexy; open, laparoscopic, or robotic route pooled as reported | Transvaginal mesh (Uphold LITE) | -1.8 (-13.8 to +10.6) |

**Figure 2** shows the reconstructed trajectories and their uncertainty. The OPTIMAL ULS median remained below the SSLF median, although the 60-month contrast included zero. In SUPeR, the estimated difference between graft-augmented SSH and vaginal hysterectomy plus ULS widened over follow-up; its 95% credible interval excluded zero from 36 months in the primary model, but not consistently in sensitivity analyses. In Menefee et al., the pooled native-tissue group had higher median failure risks than either sacrocolpopexy or transvaginal mesh, whereas the latter two curves were similar. These within-source patterns cannot be used to rank procedures across trials.

**Figure 2.**
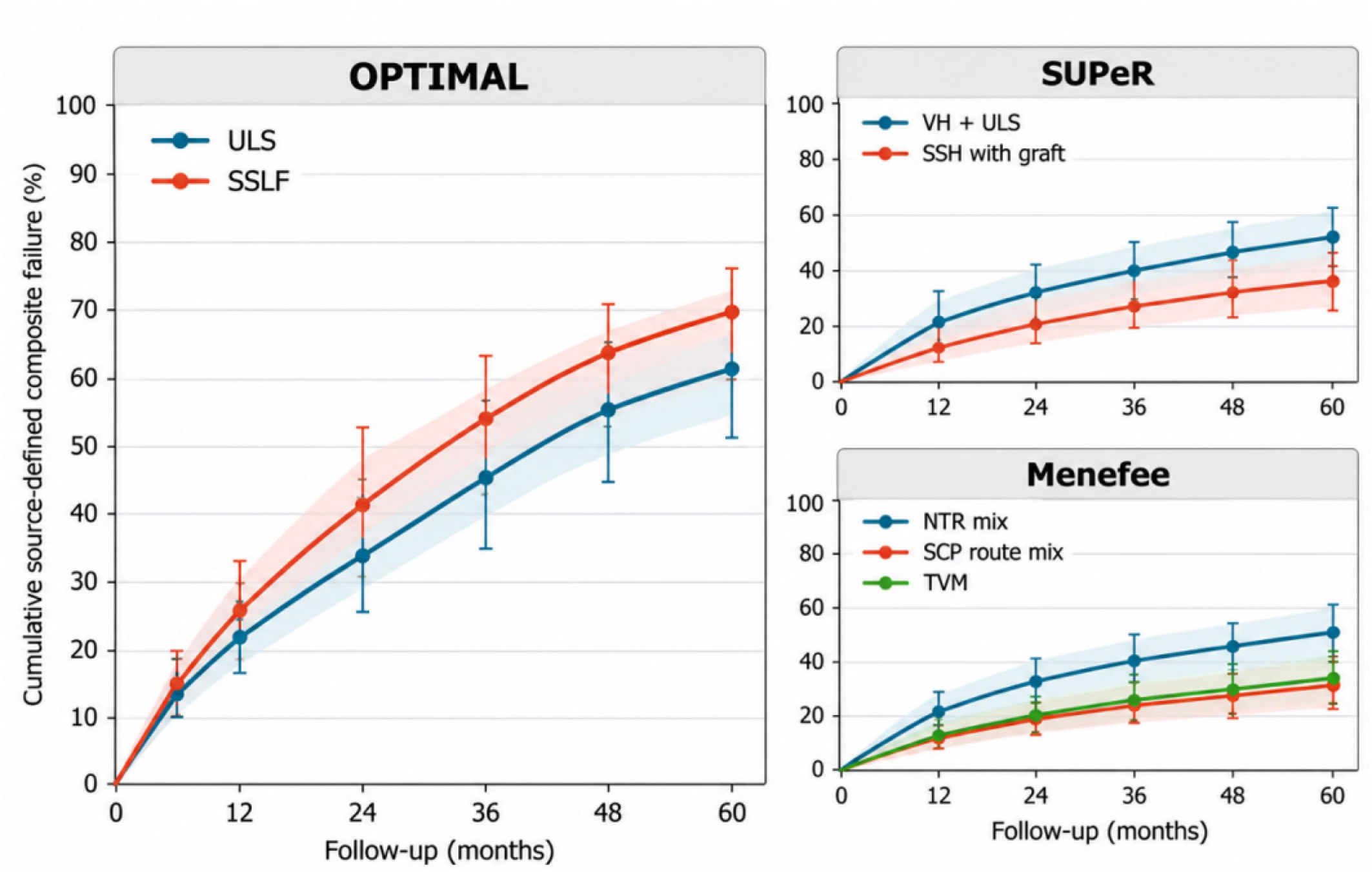
Bayesian reconstructions of source-defined cumulative clinical-composite failure. Points and whiskers represent source-reported visit estimates and 95% confidence intervals; lines and bands represent reconstructed medians and 95% credible intervals. OPTIMAL provided adjusted Kaplan–Meier estimates, SUPeR reported cumulative classified failures, and Menefee et al. reported adjusted piecewise-exponential estimates. Endpoint definitions differ across trials.

Across primary and sensitivity trajectory fits, the maximum R-hat was 1.0055 and the minimum effective sample size was 1,152, with no divergent transitions or maximum tree-depth hits. All 37 source-reported visit estimates fell within the corresponding fitted 95% predictive intervals, indicating in-sample compatibility with the input observations rather than external validation. Changes to the visit-correlation assumption or random-walk prior had modest effects on absolute trajectory estimates: the largest changes in monthly median risk, lower credible limit, and upper credible limit were 2.0, 5.0, and 2.5 percentage points, respectively (Supplementary Table S7). The SUPeR between-arm contrast was less robust: its 60-month credible interval excluded zero in the primary specification, but not in every sensitivity analysis.

### Profile associations and calculator

The four predictor associations applied by the calculator were taken from Schulten et al.’s secondary SAVE-U analysis: BMI, POP-Q Ba, age, and current smoking. The analysis also reported coefficients for overall POP-Q stage, Bp, point C, and genital hiatus (Table 5). Stage was excluded from the calculator because its estimate was imprecise and inverse; the Bp, C, and hiatus estimates were also imprecise, with confidence intervals including no association. Aa and Ap were not included in the composite-outcome predictor model. The optional levator ani association comes from a separate meta-analysis of anatomical recurrence and remains an exploratory cross-endpoint scenario [34, 35].

**Table 5.** Published prognostic coefficients reviewed for patient-profile scenarios.

| **Predictor** | **Source estimand** | **Published OR (95% CI)** | **Calculator role** |
|---|---|---|---|
| BMI, per kg/m<sup>2</sup> | Schulten et al. [34], secondary SAVE-U analysis | 1.10 (1.02-1.19) | Exploratory transport |
| POP-Q Ba, per cm | Schulten et al. [34], secondary SAVE-U analysis | 1.23 (1.01-1.50) | Exploratory transport |
| Age ≥60 vs <60 years | Schulten et al. [34], secondary SAVE-U analysis | 1.57 (0.74-3.31) | Exploratory transport; imprecise |
| POP-Q stage III/IV vs II | Schulten et al. [34], secondary SAVE-U analysis | 0.52 (0.22-1.23) | Not applied; imprecise inverse estimate |
| Current smoking vs no current smoking | Schulten et al. [34], secondary SAVE-U analysis | 2.88 (1.12-7.42) | Exploratory transport |
| POP-Q Bp, per cm | Schulten et al. [34], secondary SAVE-U analysis | 1.18 (0.91–1.51) | Not applied; imprecise |
| POP-Q C, per cm | Schulten et al. [34], secondary SAVE-U analysis | 1.04 (0.88–1.23) | Not applied; imprecise |
| Genital hiatus, per cm | Schulten et al. [34], secondary SAVE-U analysis | 0.88 (0.61–1.29) | Not applied; imprecise |
| Presence of levator ani defect vs absence | Schulten et al. [35], anatomical-recurrence meta-analysis | 1.50 (1.00-2.25) | Optional cross-endpoint extrapolation |

The computational reference profile is BMI 26 kg/m², POP-Q Ba 0 cm, age under 60 years, and no current smoking; absence of complete levator avulsion is the reference for its optional scenario. For the four eligible fixed-horizon composite risks and seven longitudinal trajectories, the calculator, available at https://mattmartunito.github.io/POP-SCOPE/, pairs a source estimate with a profile scenario and propagates uncertainty in both baseline risk and published coefficients. Source risks were not estimated conditional on the reference profile. Users may enter the available POP-Q measurements, but only Ba changes the profile scenario. Ba was associated with the source-defined composite outcome in Schulten et al.; estimates for Bp, C, and genital hiatus were imprecise and included no association, while Aa and Ap were not included in that predictor model. Age was retained despite an imprecise estimate because the calculator carries its full published uncertainty rather than filtering coefficients by statistical significance. Overall stage is not used: its coefficient was imprecise and inverse, and stage summarizes anatomical extent that partly overlaps conceptually with Ba. Other POP-Q values remain contextual inputs in the interface. Figure 3 reports a usage example of the calculator. The data shown in Figure 3 are not associated with any patient and their only intent is to provide an overview of the online tool.

**Figure 3.**
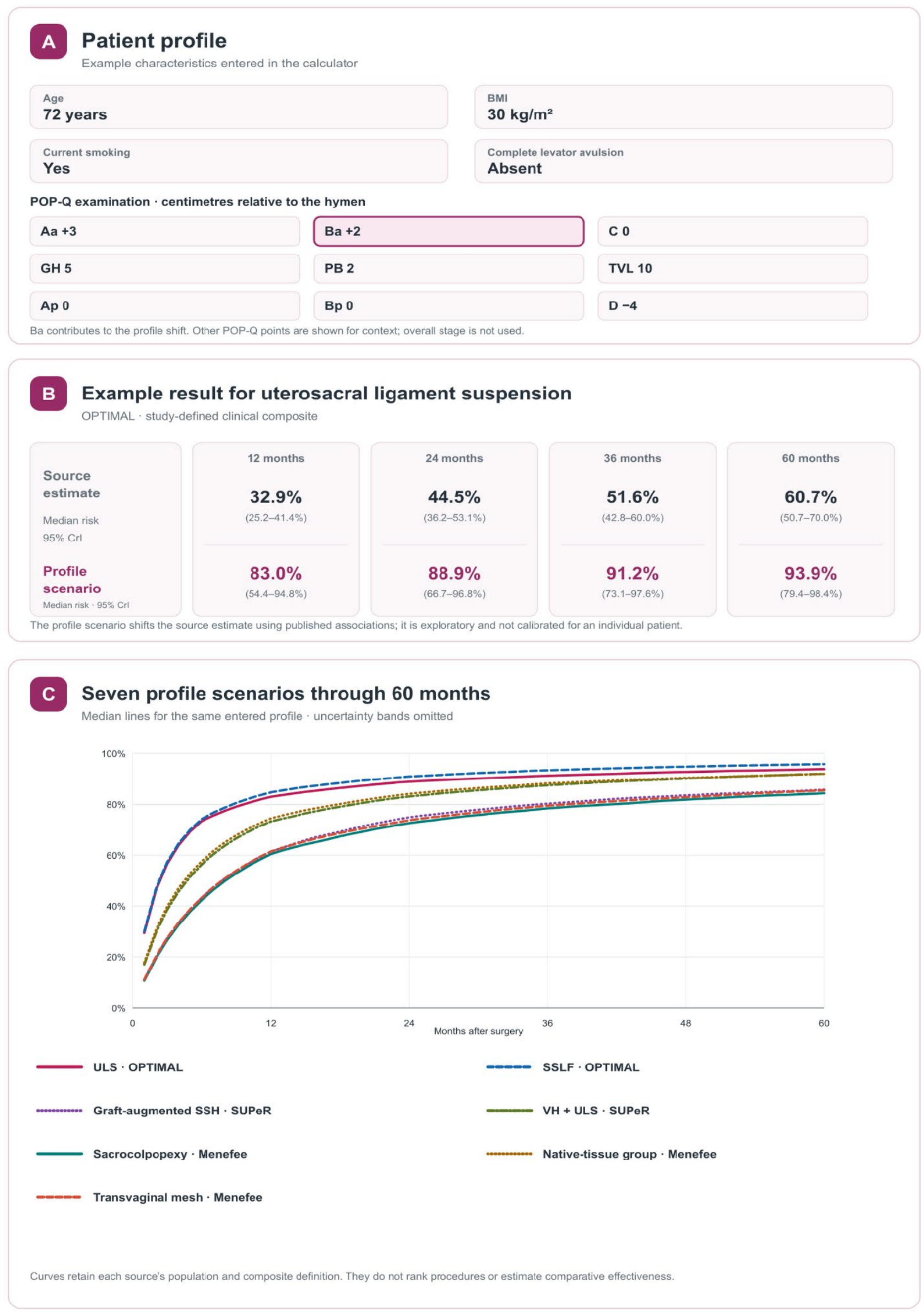
POP-SCOPE research calculator, release v1.0.1. (A) Fictional patient profile with POP-Q measurements; Ba contributes to the shift, while other points are displayed for context and overall stage is not used. (B) OPTIMAL ULS source estimates and profile scenarios at selected follow-up times. (C) Median profile scenarios for the seven source-specific trajectories; uncertainty bands are not shown. Source groups have different populations and outcome definitions, so curves are not comparative treatment effects. The data are not associated with any patient and their only intent is to provide an overview of the online tool.

### Hwang et al. trial aggregate benchmark

Among the 61 VH+USLS records in the Hwang et al. supplementary spreadsheet [15], 9 were coded as primary-composite failures under LOCF (14.8%; exact 95% CI, 7.0–26.2) and 20 under conservative imputation (32.8%; 21.3–46.0). These are alternative outcome codings for the same records, not separate cohorts. At 12 months, the frozen SUPeR VH+ULS trajectory estimated a source-defined clinical-composite failure risk of 21.6% (95% CrI, 14.8–30.8) [4]. The model-minus-Hwang difference was 6.7 percentage points (95% CrI, −5.7 to 18.4) under LOCF and −11.1 points (−25.3 to 2.9) under conservative imputation. Thus, the direction of the numerical difference depended on the missing-outcome approach.

The 61 Hwang profiles had a median age of 68.9 years, median BMI of 25.3 kg/m², and median POP-Q Ba of 3 cm. Applying the published age, BMI, and Ba associations to these profiles produced a median draw-wise mean scenario of 44.3% (95% CrI, 22.5–66.9). Smoking was unavailable, so no smoking adjustment was applied; stage was not included. The scenario was numerically higher than both observed proportions, but its broad interval overlapped both observed confidence intervals. These exploratory results do not establish overprediction or individual-level calibration: the comparison spans different trial populations and source-defined composite endpoints, and the profile scenario transports published associations to the SUPeR source estimate (Figure 4).

**Figure 4.**
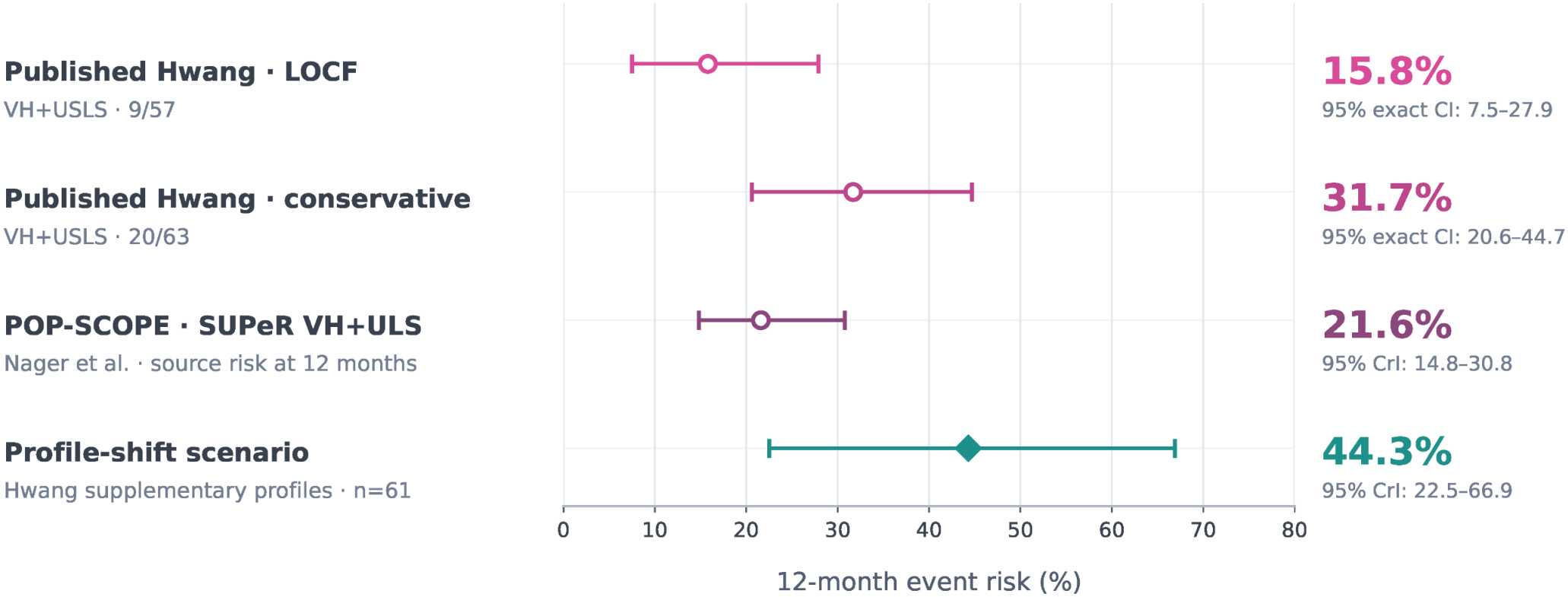
Hwang trial aggregate benchmark. Observed 12-month composite-failure proportions under LOCF and conservative imputation compared with the SUPeR VH+ULS source estimate and exploratory calculator scenario. Points show estimates; bars indicate 95% confidence intervals (observed) or credible intervals (Bayesian).

### Mauriziano Hospital cohort comparison

Among the 77 participants in the modified McCall-alone group reported by Mancarella et al. [38], 31 anterior recurrences were recorded. Operative dates ranged from 10 May 2004 to 23 August 2019. Median follow-up by the reverse Kaplan–Meier method was 40 months (95% CI, 26–48). At 18 months, the Kaplan–Meier cumulative estimate of anterior recurrence was 28.9% (95% CI, 19.8–40.9), with 40 participants at risk immediately before observations recorded at month 18 were processed. At the same time point, the SUPeR VH+ULS trajectory estimated a source-defined clinical-composite failure risk of 27.6% (95% CrI, 20.3–36.2) [4].

Applying the calculator’s age, BMI, and POP-Q Ba associations to the 77 available profiles yielded a median draw-wise mean scenario of 46.6% (95% CrI, 27.9–64.7) at 18 months. Across the five local follow-up times, scenario estimates were 39.4% (95% CrI, 21.5–59.2) at 12 months, 46.6% (27.9–64.7) at 18 months, 52.5% (33.4–69.5) at 24 months, 60.5% (41.5–75.4) at 36 months, and 70.5% (52.3–82.8) at 60 months. At each time point, the scenario median was numerically higher than both the corresponding unadjusted SUPeR estimate and the local Kaplan–Meier estimate (Figure 5; Supplementary Table S9). Smoking was unavailable, so no smoking adjustment was applied; stage was not included. The local endpoint was anterior recurrence after modified McCall culdoplasty, whereas the SUPeR endpoint was source-defined clinical-composite failure after VH+ULS. The profile scenarios therefore do not estimate local recurrence or establish calibration.

**Figure 5.**
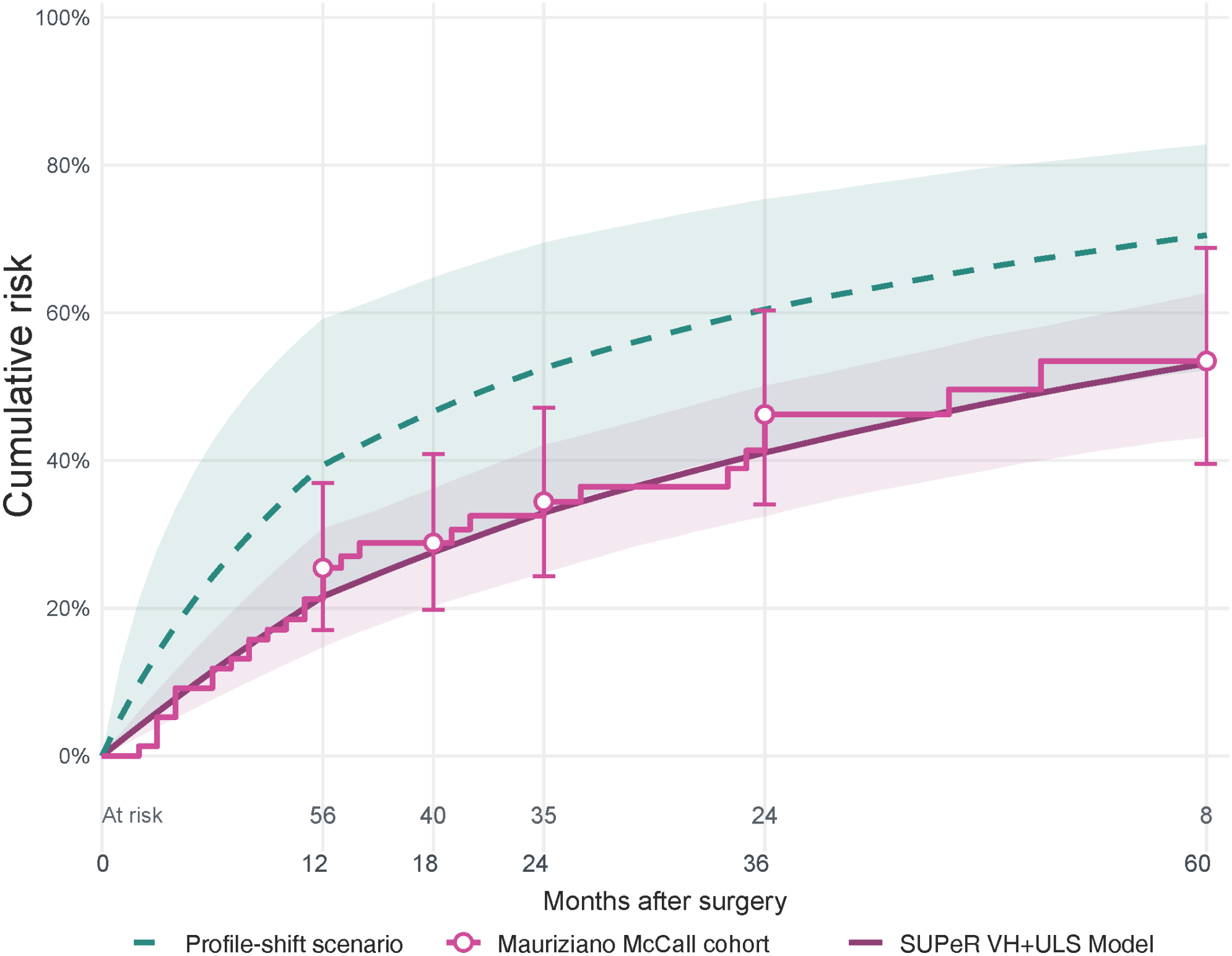
Mauriziano cohort and SUPeR VH+ULS comparison. Local anterior recurrence is shown by Kaplan–Meier steps and 95% confidence intervals; the SUPeR VH+ULS source estimate by a line and 95% credible band; and exploratory calculator scenarios for 77 profiles by points and 95% credible intervals. Numbers at risk refer to the local cohort. Surgical procedures and endpoints differ.

By month 18, 21 recurrences and 17 censoring times had been recorded. The risk set of 40 comprised participants still under observation immediately before events and censorings recorded at month 18 were processed. Because follow-up times were recorded in whole months, participants with an event or censoring time of 18 months were included in that risk set. Participants without a documented recurrence were right-censored at their last recorded follow-up; the reason follow-up ended was unavailable.

## Discussion

### Principal findings and proof of concept

This study demonstrates the feasibility of integrating heterogeneous published evidence on pelvic organ prolapse surgery into a Bayesian framework and translating the resulting estimates into an interactive research calculator. POP-SCOPE was developed through three interconnected stages: identification and organization of clinical evidence, Bayesian estimation of absolute risks and longitudinal outcomes, and implementation of these estimates in a calculator incorporating exploratory patient-profile scenarios. The evidence catalogue included 28 publications and 58 study-treatment groups. Quantitative analyses produced fixed-horizon risk estimates for 16 treatment arms across eight randomized comparisons and seven source-specific longitudinal trajectories through 60 months. The resulting calculator provides a practical proof of concept for presenting literature-derived risks, temporal patterns, and uncertainty alongside patient-profile scenarios. We subsequently examined this approach using two additional sources of clinical data involving uterosacral-based apical support: the Hwang randomized trial and a secondary analysis of the modified McCall group reported by Mancarella et al. These complementary analyses helped identify the methodological requirements for progressing from an evidence-based research tool to clinically calibrated decision support.

### Evidence synthesis and model performance

A central methodological consideration was the substantial heterogeneity of surgical procedures, populations, outcome definitions, and follow-up across the literature. POP-SCOPE addresses this complexity by retaining source-specific estimates, avoiding inappropriate pooling, and distinguishing fixed-horizon observations from longitudinal outcomes. The Bayesian longitudinal models reproduced the reported aggregate estimates with satisfactory computational diagnostics, and sensitivity analyses indicated that reconstructed absolute-risk trajectories were generally stable across alternative assumptions about within-arm correlation and prior variability. All 37 published follow-up estimates were contained within the corresponding fitted predictive intervals, although this agreement reflects compatibility with the data used for model construction and does not establish external predictive performance. The models therefore provide a statistically coherent representation of the available evidence, including uncertainty, while preserving the clinical context of each estimate. Across the three longitudinal sources, five-year composite-failure risks for study-defined vaginal native-tissue groups ranged from 53.2% to 69.5%. These values describe different source populations and outcomes and cannot be interpreted as a common measure of procedural effectiveness.

### Relationship to existing evidence and clinical guidance

Contemporary guidelines and comparative evidence syntheses evaluate surgical effectiveness alongside safety, patient characteristics, and clinical judgment [30–32]. The 2026 network meta-analysis by Nguyen et al. [33] compared 24 apical procedures across 58 randomized trials, identifying lower anatomical recurrence after selected mesh-based procedures at 1–3 years, while also documenting inconsistency in some indirect comparisons. POP-SCOPE offers a complementary perspective by reconstructing absolute-risk estimates and longitudinal patterns from the information reported by individual studies. Its contribution lies in preserving the relationship between each estimate and its underlying procedure, population, endpoint, and follow-up. This distinction is particularly relevant when published treatment groups combine different surgical techniques or routes, as in Menefee et al., or when operative approaches and anatomical outcomes vary substantially, as reported for lateral suspension [13, 14, 19, 22, 24, 46]. By retaining these distinctions, the framework provides a structured evidence layer that can inform clinical counselling and subsequent development of individualized prediction models.

### The calculator as a proof of concept for individualized decision support

The main translational contribution of POP-SCOPE is the demonstration that source-specific Bayesian estimates can be incorporated into an interactive calculator linking published outcomes with patient characteristics. The interface presents the original literature-derived estimate together with its uncertainty and an exploratory profile scenario based on published prognostic associations. These scenarios incorporate age, body mass index, POP-Q Ba, and smoking status using coefficients derived from the secondary SAVE-U analysis [34], with an optional levator-avulsion association drawn from a separate anatomical-recurrence meta-analysis [35]. This approach makes it possible to explore how changes in patient characteristics influence a source-derived risk estimate while maintaining the distinction between the published evidence and the adjusted scenario. However, the baseline risks were not estimated conditional on the calculator’s reference profile, and the prognostic associations were transported across procedures, populations, and follow-up periods. The implementation therefore establishes the computational and practical feasibility of patient-profile adjustment but does not yet establish the accuracy of individualized predictions. This distinction defines the next stage of POP-SCOPE development: moving from exploratory risk scenarios to calibrated, procedure-specific clinical estimates.

### Exploratory assessment using additional clinical data

To explore the applicability and limitations of POP-SCOPE beyond the data used for model fitting, two complementary clinical sources involving vaginal apical support were examined. The first analysis used the vaginal hysterectomy plus uterosacral ligament suspension arm of the Hwang randomized trial [18] as a 12-month aggregate benchmark for the SUPeR VH+ULS trajectory. Among the 61 available VH+USLS records, primary-composite failure was 14.8% (9/61; exact 95% CI, 7.0–26.2) under last-observation-carried-forward (LOCF) and 32.8% (20/61; 21.3–46.0) under conservative imputation. These were alternative codings of the same records. The SUPeR estimate was 21.6% (95% CrI, 14.8–30.8); model-minus-Hwang differences were 6.7 percentage points (95% CrI, −5.7 to 18.4) under LOCF and −11.1 points (−25.3 to 2.9) under conservative imputation. Thus, the direction of the numerical difference depended on the missing-outcome approach. Applying the calculator’s age, BMI, and POP-Q Ba associations to the 61 Hwang profiles yielded a median draw-wise mean scenario of 44.3% (95% CrI, 22.5–66.9), numerically higher than both observed proportions. Its wide interval reflects uncertainty in the source estimate and transported associations; the scenario does not establish individual-level calibration. Although both trial arms involved VH+ULS, the study populations and source-defined composite endpoints differed.

The second analysis examined anterior anatomical recurrence among 77 patients in the modified McCall-alone group reported by Mancarella et al. [38]. At 18 months, the Kaplan–Meier estimate of anterior recurrence was 28.9% (95% CI, 19.8–40.9), compared with a SUPeR VH+ULS clinical-composite failure estimate of 27.6% (95% CrI, 20.3–36.2). Applying the published associations for age, BMI, and POP-Q Ba to the 77 profiles yielded an exploratory scenario of 46.6% (95% CrI, 27.9–64.7). Scenario medians were also numerically higher than both the local Kaplan–Meier estimates and unadjusted SUPeR estimates at 12, 24, 36, and 60 months (Figure 5; Supplementary Table S9). These estimates describe different procedures and endpoints: anterior recurrence after modified McCall culdoplasty and source-defined clinical-composite failure after VH+ULS. Their uncertainty intervals overlap at 18 months, but this cannot establish agreement or calibration. The shared involvement of uterosacral support and the retrospective comparison of modified McCall and Shull provide anatomical context, not evidence that the procedures or their risks are interchangeable [42]. Smoking information was unavailable, and POP-Q stage was not included in the profile adjustment.

Together, these analyses illustrate why stable model estimation does not by itself establish the clinical validity of profile scenarios. The Hwang benchmark shows that interpretation depends on how missing outcomes are handled; the Mauriziano analysis shows how transported associations can shift estimates when the local endpoint and procedure differ from the source evidence. Reliable, individualized prediction will require procedure-specific baseline risks and evaluation in patient-level cohorts with compatible populations, endpoints, and follow-up.

### Toward multicentre calibration and clinical validation

The next step in POP-SCOPE development will be to establish whether the source-specific framework can support reliable, individualized risk estimation using patient-level clinical data. This will require a multicentre, multi-procedure dataset encompassing different surgical approaches, patient profiles, and follow-up durations, with harmonized definitions of anatomical recurrence, symptomatic failure, retreatment, and composite outcomes. Such data would enable estimation of procedure-specific baseline risks, assessment of prognostic associations within the relevant populations, and evaluation of potential differences in predictor effects across surgical techniques. Individual event times, censoring information, and longitudinal follow-up would also support more direct modelling of time-dependent risk. Model development should be followed by independent validation across centres and surgical populations, including assessment of calibration, discrimination, and clinical utility. Attention should be given to the agreement between predicted and observed risks at clinically relevant follow-up horizons. Existing individual-level prediction studies [47] and the external validation findings of Kessels et al. [48] further emphasize the importance of evaluating models against their intended clinical endpoints. A collaborative multicentre approach would allow the current exploratory calculator to evolve into a more reliable instrument for procedure-specific counselling and shared decision-making.

### Individual-level data sharing and Open Science

The development of POP-SCOPE also highlighted a broader limitation of the clinical literature: the restricted availability of participant-level data. Although published aggregate results allowed reconstruction of source-specific risks and trajectories, they did not provide the joint distributions of patient characteristics and outcomes, individual event times, or covariance structures needed for direct development and calibration of individualized models. Wider adoption of FAIR principles and Open Science practices could substantially improve the reproducibility and clinical utility of surgical-outcome research. Sharing well-documented de-identified datasets, standardized outcome definitions, data dictionaries, and analysis code would facilitate independent reanalysis, external validation, and collaborative model development, subject to appropriate privacy and institutional governance safeguards.

Strengths and limitations. The main strengths of this study are its source-specific treatment of heterogeneous evidence, explicit propagation of uncertainty, longitudinal Bayesian reconstruction, and integration of quantitative results into a functional research calculator. Nevertheless, several limitations should be acknowledged. The evidence corpus was assembled selectively rather than systematically, and no formal risk-of-bias assessment was performed. Some procedures were represented by limited observations or pooled treatment groups, and the absence of reported covariance between repeated estimates required assumptions in the longitudinal models. Although sensitivity analyses supported the stability of absolute-risk trajectories, the reconstructed estimates remain dependent on the published aggregate inputs and their methodological characteristics. The calculator relies on prognostic associations obtained primarily from one secondary trial analysis, without access to their joint coefficient covariance or direct estimates of their transportability across procedures. The Hwang aggregate benchmark was sensitive to missing-outcome assumptions, while the Mauriziano analysis involved a distinct surgical procedure and anatomical endpoint, selection criteria excluding early reoperation, and censoring whose potential informativeness could not be assessed; neither constitutes an external patient-level validation of the calculator. These limitations primarily affect clinical generalizability and individualized prediction, defining the data and methodological developments needed for subsequent validation.

Overall, POP-SCOPE establishes a proof of concept for integrating heterogeneous surgical evidence, Bayesian risk modelling, and patient-profile exploration within a single interactive framework. The reconstructed trajectories provide accessible, source-specific descriptions of how published surgical-outcome risks and uncertainty change over time, which can inform discussions of the available evidence at clinically relevant follow-up horizons. The exploratory clinical analyses identify the challenges of applying these estimates to individual patients. Multicentre data integration, procedure-specific calibration, and independent clinical validation remain essential for individualized decision support in pelvic organ prolapse surgery.

## Conclusion

POP-SCOPE demonstrates the feasibility of translating heterogeneous published evidence on pelvic organ prolapse surgery into an interactive Bayesian research calculator. By integrating source-specific absolute-risk estimates, reconstructed longitudinal trajectories, and exploratory patient-profile scenarios, the framework makes time-specific surgical risks and their uncertainty accessible for discussion of published outcomes. The Bayesian models showed satisfactory computational performance and stable reconstruction of source-reported estimates, while the exploratory Hwang and Mauriziano analyses highlighted the challenges of transporting published risks across populations, procedures, and endpoint definitions. Multicentre, multi-procedure patient-level data, harmonized outcomes, procedure-specific calibration, and independent validation are required before the calculator can support reliable, individualized prediction. POP-SCOPE provides an evidence-based foundation for that development.

## Declarations

### Ethics approval

This study was based exclusively on published aggregate clinical evidence and secondary analyses of previously collected, de-identified patient data from published studies. No new patients were enrolled, and no additional clinical data were collected.

### Consent to participate

No new patient recruitment or contact occurred, and no additional informed consent was sought for the present analyses.

### Author contributions

Sara Hussein Aly: Conceptualization, Data curation, Formal analysis, Investigation, Methodology, Validation, Visualization, Writing – original draft, Writing – review & editing; Matteo Martina: Conceptualization, Data curation, Formal analysis, Investigation, Methodology, Software, Validation, Visualization, Writing – original draft, Writing – review & editing; Stefano Pautasso: Visualization, Writing – original draft, Writing – review & editing; Matteo Mancarella: Visualization, Writing – original draft, Writing – review & editing; Annamaria Ferrero: Visualization, Writing – original draft, Writing – review & editing; Lorenzo Novara: Conceptualization, Visualization, Supervision, Writing – original draft, Writing – review & editing; Luca Giuseppe Sgró: Conceptualization, Visualization, Supervision, Writing – original draft, Writing – review & editing.

### Data and code availability

The POP-SCOPE calculator release, including its HTML source, published aggregate inputs, distributed trajectory draws, model scripts, and browser verification results, is archived at https://github.com/MattMartUniTO/POP-SCOPE/tree/v1.0.1. The versioned snapshot is available at https://github.com/MattMartUniTO/POP-SCOPE/archive/refs/tags/v1.0.1.zip. Source-level results are provided in Supplementary Tables S1–S9. The de-identified analysis dataset for the 77-patient secondary cohort analysis is deposited in Zenodo (**10.5281/zenodo.24366282)**. Direct identifiers, raw medical records, and participant-level trial data are not included in the public release.

### Protocol registration

This evidence-modeling study was not prospectively registered.

### Declaration of generative AI use

The author(s) declared that generative AI was used in the creation of this manuscript. During the preparation of this manuscript, the author(s) used ChatGPT to improve the readability and language of the manuscript. After using this tool, the author(s) reviewed and edited the content as needed and take full responsibility for the content of the publication.

